# Balancing centralized response and local flexibility: A case study on decision-making in a rapidly emergent pandemic

**DOI:** 10.64898/2026.12.26.26371506

**Authors:** Christine Fahim, Sierra J. Sweet, Lames Danok, Claire R. Gapare, Jamie M. Boyd, Stefan Baral, Adrienne K. Chan, Antoinette Handley, Beate Sander, Sulaiman Lakoh, Stephen Sevalie, Bailah Molleh, Sharmistha Mishra, Sharon E. Straus

**Affiliations:** Knowledge Translation Program, Li Ka Shing Knowledge Institute, St. Michael’s Hospital, Unity Health Toronto, Ontario, Canada; Institute of Health Policy, Management and Evaluation, Dalla Lana School of Public Health, University of Toronto, Toronto, ON, Canada; Department of Epidemiology, Bloomberg School of Public Health, Johns Hopkins University, Baltimore, MD, USA; Department of Medicine, Temerty Faculty of Medicine, University of Toronto, Toronto, ON, Canada; Sunnybrook Research Institute, Toronto, ON, Canada; Department of Political Science, University of Toronto, Toronto, ON, Canada; Department of Medicine, College of Medicine and Allied Health Sciences, University of Sierra Leone, New England, Freetown, Sierra Leone; Ministry of Health and Sanitation, Government of Sierra Leone, New England, Freetown, Sierra Leone; Sustainable Health Systems Sierra Leone, Freetown, Sierra Leone; Institute of Medical Science, Temerty Faculty of Medicine, Toronto, ON, Canada; MAP Centre for Urban Health Solutions, Unity Health Toronto, Toronto, ON, Canada

**Author notes:** Corresponding author: (CF).

## Abstract

Decisions concerning rapidly emergent infectious diseases must be made rapidly and often under conditions of uncertainty. Learning retrospectively from recent experiences can advance pandemic preparedness. We conducted a comparative case study with diverse actors to understand the processes of designing and implementing Coronavirus disease 2019 (COVID-19) public health policies and to identify lessons for future pandemic preparedness. We present two case studies pertaining to the establishment of COVID-19 early public health measures and vaccine prioritization policies. Participants included actors involved in designing and/or implementing COVID-19 policy in Ontario, Canada between January 1, 2020 and May 31, 2022. Participants were recruited using purposive and snowball sampling and participated in a semi-structured interview. Transcripts were thematically analyzed using open and axial coding. Thematic analysis was guided by Miles and Huberman’s data display matrices to facilitate within and across case comparisons. We interviewed 60 participants (35 provincial or federal decision-makers/advisors and 25 community representatives). Public health measures were initially decentralized, with decisions made at the municipal level, but became increasingly centralized to the provincial level over time. Conversely, the vaccine response was initially centralized but evolved into a collaborative and adaptive process that centered community leadership. The case studies demonstrate that future pandemic response must include a clear, testable, and rapidly implementable plan with guidance on jurisdictional decision-making, mechanisms to rapidly and meaningfully engage communities in decision-making, better integration of public health expertise, and clarity on roles and coordination across government, researchers, communities and other sectors.

This study highlights the tensions between centralized coordination and local flexibility in pandemic response. It demonstrates the critical role of public health units and community organizations in shaping policy to support implementation and highlights the need for rapidly implementable pandemic governance structures and coordination mechanisms.

## Introduction

Responses to rapidly emergent pandemics are often made under conditions of uncertainty; choices made in the earliest phases can shape the course of the response. In chronic infectious disease pandemics such as HIV and tuberculosis, the field has had years to shape its response through evidence accumulation and experience. However, decisions concerning rapidly emergent infectious disease outbreaks must be made within hours, days or weeks, often before reliable data are available. As a result, learning retrospectively from past events allows us to prepare for future health emergencies. COVID-19 was a recent, rapidly emergent infectious disease pandemic that facilitates an exploration of the processes by which pandemic protocols and decision-making were operationalized. It offers a case through which to explore how decisions were made and what can be learned to strengthen future preparedness.

Previous emergencies, including the SARS outbreak in 2003 and the H1N1 pandemic in 2009 generated important lessons for public health governance in Canada, including the identification of fragmentations in federal-provincial-and municipal responsibilities and communication.^1–3^ Following SARS, Canada established the Public Health Agency of Canada (PHAC) in efforts to strengthen intergovernmental coordination and infectious disease surveillance and capacity.^4^ Several reports following these emergencies highlighted the need for pandemic preparedness exercises to clarify roles and accountabilities, decision-making and communication processes.^1–3^ COVID-19 policy decision-making was influenced by multiple factors, including evolving scientific evidence, institutional structures, priorities shaped by political factors, and public health system capacity.^5, 6^ While several reports have examined the outcomes of specific COVID-19 policies, the processes to shape these decisions, and whether these aligned with existing pandemic preparedness recommendations, has not been comprehensively described.^6, 7^

The objective of this study was to describe the central tenets of the COVID-19 response, early public health measures and vaccine prioritization and distribution, to systematically describe the processes of policy decision-making and implementation in order to inform more comprehensive pandemic preparedness plans.

## Materials and Methods

### Context

The province of Ontario, Canada provides an opportunity to explore how decisions were made and enacted at the height of the COVID-19 pandemic. Ontario is the most populous province in Canada representing 39% of Canada’s population, and recorded the highest number of COVID-19 cases in the country.^8^ In Canada, provinces and territories hold primary jurisdiction over the delivery of health services, while the federal government provides national guidance, funding, and regulatory oversight. The Ontario Ministry of Health sets public policy that is often guided by advice from the Provincial Chief Medical Officer of Health (CMOH) in partnership with advisors such as Public Health Ontario (which was also established after SARS).^6, 9^ The CMOH is responsible for public health surveillance, while Public Health Ontario advises the CMOH and coordinates with federal agencies such as the PHAC.^6^ Public health units in the province are decentralized, municipal decision-makers who provide public health services using the standards established by the Ministry of Health.^6^ They can set and enforce local policies, though these must be within established Ministry standards. Many public health units often work in partnership with community-based organizations to lead implementation of public health efforts at the municipal level.

### Study design

We conducted a qualitative case study, guided by Barlett and Vavrus’ comparative case study methodology, which emphasizes networked rather than bounded cases.^10^ That is, rather than considering every case to have a clear scope and boundary, we examined the context around each policy and considered the intersections.^10^ The study is reported in accordance with the Consolidated Criteria for Reporting Qualitative Research (COREQ, Supp. File 1).^11^

### Eligibility criteria

We recruited decision-makers, advisors, and community representatives responsible for the design or implementation of COVID-19 policies in Ontario between January 1, 2020, and May 31, 2022. Decision-makers were defined as actors who led public health policy decisions, such as elected officials. Advisors represented actors who provided formal advice and recommendations used to shape policies, such as governmental public health officials. Our primary target audiences were actors at the provincial and municipal levels, however, federal actors were also sampled to provide a national perspective on national policies that influenced provincial actions.^12^ In addition, we recruited community representatives, defined as the individuals or organizational representatives that formally collaborated with decision-makers, advised/interacted with decision-makers in an ad-hoc fashion, or did not directly interact with decision-makers, yet were responsible for implementing COVID-19 policies in their communities. We aimed to purposefully recruit diverse community representatives of populations that were disproportionally affected by COVID-19 due to risk severity (e.g. long term care, older adults), occupational risk (e.g., clinical, frontline workers), and exposure risk caused by structural or socioeconomic inequities (e.g., household density, racialized communities).^13–20^

We acknowledge the importance of Indigenous leadership and sovereignty in the COVID-19 response in Ontario.^21, 22^ Indigenous communities and organizations were not included in this study as our team did not have the partnerships, expertise, and resources required to conduct this work in a meaningful and ethically responsible way.

### Recruitment and sampling

We aimed to achieve theme saturation across decision-maker/advisor perspectives and community perspectives, as well as the provincial versus municipal levels. A multi-disciplinary study steering committee, composed of researchers, public health and policy experts, clinicians, and representatives of community-based organizations, identified actors for purposeful and snowball recruitment. Participants were recruited using professional networks, LinkedIn, and publicly available contact information. Interviewed participants recommended additional participants.

Study invitation letters were sent via email with up to three reminder emails.^23^ Community representatives were offered compensation for participation; decision-makers and advisors were not compensated. The interviewers did not have relationships with the participants.

### Data collection

Semi-structured interviews were conducted in English remotely via Zoom (Zoom Communications Inc., San Jose, United States) by a research scientist (CF, PhD) or research coordinator (CRG, MScPH) with qualitative training. Interviews were conducted between May 2024 and March 2025. Two versions of the interview guide were developed (municipal/community actors and provincial/federal actors) and tailored to participant type (decision maker/advisor or community representative). The guides included questions on how COVID-19 policy decision-making and implementation occurred (Supp. File 2). Interview guides were reviewed by the steering committee, piloted and revised for clarity and content prior to data collection.

Interviews were scheduled for 60 minutes and attended by the participant, the interviewer, and a research staff. Verbal informed consent was obtained prior to all interviews. Interviews were recorded, transcribed verbatim using NVivo Transcription, verified for accuracy, and shared with the participant for member checking.^24^ A research coordinator (CRG) or research assistant (SJS) kept field notes during interviews, which were used to track emergent themes and support case analysis. Transcripts were de-identified prior to analysis.

### Data analysis

Demographic data were summarized descriptively. Transcripts were analyzed thematically using open and axial coding.^25^ Two researchers (CRG, SJS) independently coded four transcripts to develop a codebook, which tagged cases by participant type and included codes on: involvement in the COVID-19 policy response, perceptions on how decisions were made, processes of developing and/or implementing policies, actors involved, enablers and barriers to processes of decision making, and suggestions for future response. Coding discrepancies were resolved through discussion, with a third reviewer (JMB, CF) available as arbiter. These four transcripts were re-coded until an inter-rater reliability ≥0.70 was achieved. Following this, 20% (n=12) of the transcripts were double-coded in rounds of four transcripts, with an overall substantial inter-rater reliability (κ = 0.74). The remaining transcripts were single-coded then reviewed and verified by a second coder (CRG, SJS).

Thematic analysis was guided by Miles and Huberman’s data display matrices to facilitate within- and across-case comparisons.^26^ Themes were identified and were categorized by level (municipal, provincial) and actor (decision-maker/advisor or community representative). The steering committee reviewed and provided input on the preliminary themes.

Salient quotes are provided in the results as thick descriptions of identified themes. We aimed to describe dominant patterns in the data, with attention to succinctness, context, and representation, in line with qualitative reporting standards.^26^

### Ethics

Ethics approval was obtained from Unity Health Toronto Ethics Review Board (Study number 23-252).

### Reflexivity statement

Our research team made a significant effort to ensure that positionality was continuously considered, reflected on, and that any potential biases were identified and mitigated. All members of the research team completed positionality and bias reflection exercises via an intersectionality reflection workbook; steering committee members were encouraged to do the same.^27^ The core research team (CRG, SJS, LD, JMB, CF) also engaged in structured monthly reflection exercises throughout the project to examine positionality and potential biases affecting recruitment, data collection or interpretation (continued in Supp. File 3).

## Results

We invited 132 participants to participate in the interviews (28 federal, 40 provincial and 64 municipal; 11 were decision makers, 62 were advisors, and 59 were community representatives). We interviewed 60 participants (Fig 1). Each of the seven Ontario regions (i.e., North West, North East, East, Central East, Toronto, Central West, and South West) were represented by at least one participant, with the exception of the North West region.

**Fig 1.**
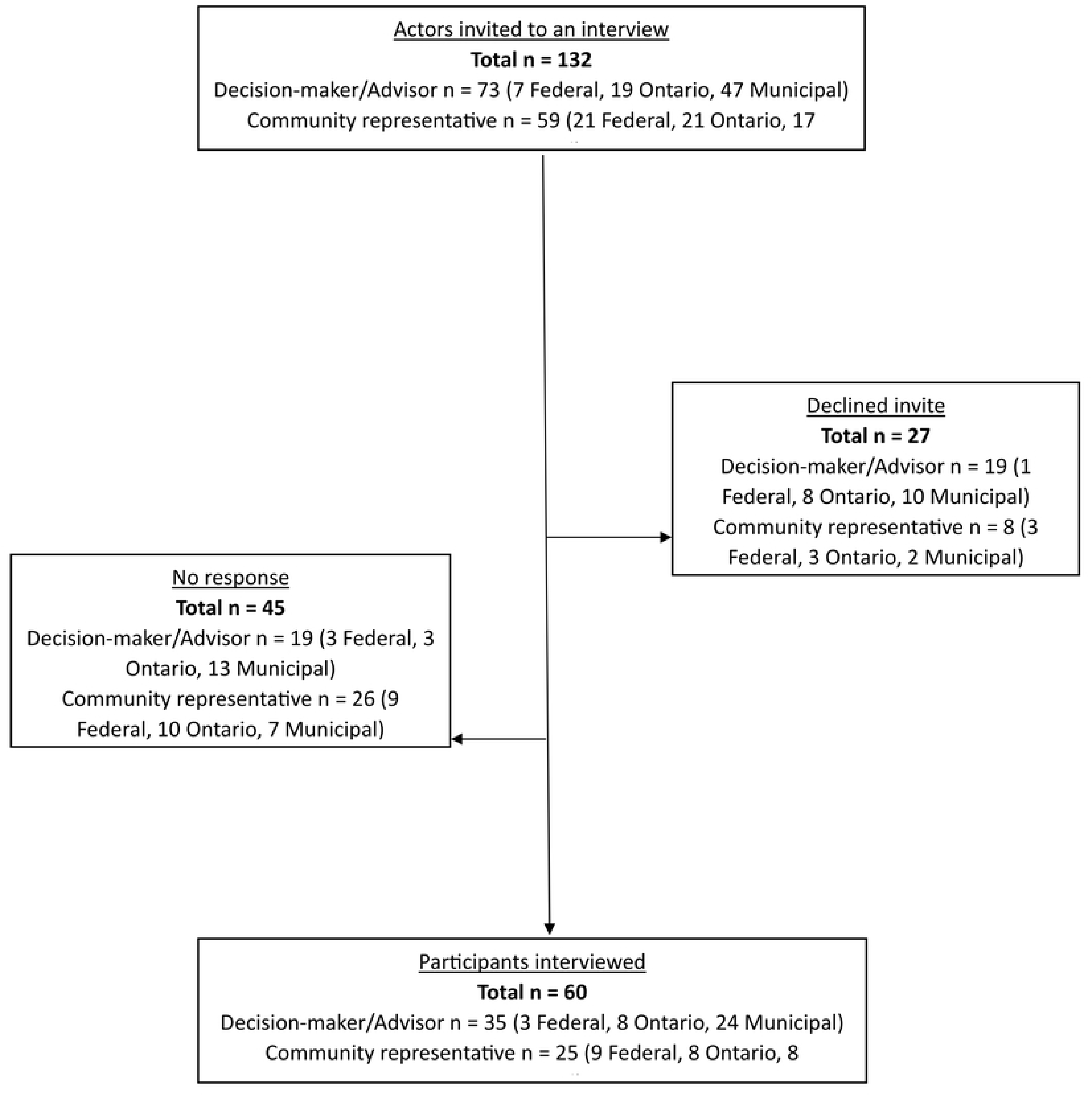
Participants. Flow chart diagram illustrating the interview selection process.

### COVID-19 Public health measures

The first case study explored decision-making for COVID-19 public health measures in Ontario. During the early stages of COVID-19, these measures were largely decentralized and often determined locally by municipal Medical Officers of Health. Public health units exercised discretion, independently issuing masking mandates and other restrictions based on regional epidemiology and community need. Local surveillance data, including neighborhood-level trends and outbreak investigations frequently informed these municipal measures. This early phase reflected a bottom-up model of governance characterized by local tailoring and rapid responsiveness. Many of these policies were developed and implemented under the provincial Health Protection and Promotion Act (the provincial legislation to manage health hazards and prevent the spread of disease) and prior to the provincial government’s declaration of an emergency. As one municipal advisor noted,

> “*Early, in the pandemic…You had all 35 health units across Ontario trying different things…I remember one health unit issued a medical directive for masking weeks before anyone else*” (Advisor, Municipal, A20).

As a result, there was variation across public health units, with the larger health units often driving the response. The leadership of these larger units often led to a “critical mass” of public health unit support for a policy, which subsequently prompted adoption at the provincial level, as described in the following quote,

> *“coalition of support, you saw it [public health measure policy] being implemented across the province in different health units…the government can see it’s kind of being more or less accepted in most place[s], so then the provincial government’s willing to do it. And that’s when it trickles down to all those other health units who’ve been lagging behind, not sticking their neck out, and waiting for direction”* (Advisor, Municipal, A20)

The effective implementation of these measures required extensive coordination within and across municipalities. Public health units and diverse community sectors, including long-term care, schools and childcare settings, workplaces, shelters, hospitals, faith and community groups, and community health and municipal services, worked in collaboration to determine the approaches to facilitate the practical application of public health measures. This resulted in policies and implementation supports related to outbreak management, case and contact management, isolation, and infection prevention and control. Policies also included wraparound supports (e.g., housing, food security) and the adaptation of service delivery models such as virtual health care to reduce COVID-19 transmission while maintaining essential services.

Participants strongly emphasized that public adherence to these measures improved not through top-down messaging, but through community-led engagement and peer-to-peer communication, particularly when policies did not consider implementation-related barriers, as described in the following quote,

> *“Making sure you’re distancing if you have COVID in your house, you know, who you can interact with, who you can’t, and for how long…some of those directives didn’t account for the fact that some people are living in situations where you can’t implement those measures easily…that impacted how those individuals felt and how they felt that they could implement the measures”* (Advisor, Municipal, A23)

In some cases, public health units acted as technical advisors and system conveners, helping partners interpret evolving guidance and adapt measures to local capacities. However, the processes of how communities were engaged varied widely. Some community representatives were engaged through formal engagement processes, whereas others were engaged ad-hoc due to a lack of pre-existing relationships or engagement structures. One notable success was the High Priority Community Strategy, a program described as ‘fundamental to the effective COVID-19 response’ (CR2). The Strategy provided flexible funding for community ambassadors to provide tailored strategies in marginalized low-income, and racially diverse communities that were especially affected by COVID-19 (e.g., Durham, Peel, Toronto). Despite the success of this initiative, municipal and provincial advisors and community representatives described the lack of early and established community engagement processes to inform policy decision-making as a gap, as demonstrated in the following quotes,

> *“I think we could have initiated engagement partnerships sooner…it could have been more systematic in terms of not just one-off ‘oh we have an issue here, we need to engage them”* (Advisor, Municipal, A24)
>
> “*that level of like, back and forth relationship…was not created or sustained. It was like, we’re throwing a lot of information out. We were hoping people were getting it, it seemed like a few people, but we never then heard anything*” (Community Representative, Provincial, CR20)

As COVID-19 progressed, participants consistently described a shift toward centralized decision-making under Ontario cabinet control, including decisions over masking, closures, and re-opening policies. Central to the decision-making process at the provincial level was the Public Health Measures Table, which brought together public health experts, including scientists from Public Health Ontario, to review emerging evidence and advise the Chief Medical Officer of Health. The Table assessed epidemiological trends, transmission dynamics, social vulnerabilities, and the consequences of proposed measures and engaged in deliberations aimed at balancing public health protection with broader societal and political impacts.

Many participants described public health measure policies as ultimately developed by cabinet and other elected officials. Participants described that these top-down decisions were communicated to public health units, who were expected to implement the policies and were discouraged from enacting local deviations. As a result, municipal participants described an erosion of local autonomy as the COVID-19 pandemic evolved. As one participant explained,

> “*COVID measures started as more grassroots and then became much more top-down later on…Later on in the pandemic, it shifted much more to a top-down approach, where decision-making was central, was provincial, and there was no leeway, really, at the local level to institute any additional orders– or it was very frowned upon*” (Advisor, Municipal, A17).

This approach persisted for the remainder of the COVID-19 response, with participants describing top-down directives both to implement and to roll-back public health measures, such as mask mandates, gathering restrictions, and mandatory vaccinations. Participants also described a revocation of supportive policies such as paid sick leave, which were perceived to be discontinued prematurely due to a ‘lack of political will’. A minority of participants noted that municipal attempts to diverge from provincial policies were met with political pressure or threats to funding. As noted by one participant,

> “*There was a phase… where the [Ontario] government began to mandate that nobody could go above and beyond provincial restrictions or directives…they made it very clear that we weren’t allowed to [put measures in place]. Sometimes funding would be threatened, access to different services or required infrastructure would be threatened*” (Advisor, Municipal A20).

Municipal actors noted that despite being in communication with the province, the top-down directives did not always align with the local-level recommendations or needs. This led to a tension between local and provincial decision-makers, with public health units describing efforts to push back during meetings, although this did not always impact the ultimate policy decision. Participants also described the difficult balance of establishing consistent provincial-level policies, which seemed to be favored by provincial-level decision makers, versus being responsive to community needs, which was favored by the municipal public health units, as seen in the following quote,

> *“If you bring the measures based on the situation in one area, there will be some unhappy regions. And if you make it color-coded [i.e.: Ontario’s framework that used local risk levels to determine level of public health measures and restrictions], here is green, here is red, they’re [municipalities] not happy either”* (A18)

Participants described a need to identify where policies require uniformity versus where flexibility would allow for a more tailored local response.

Finally, we identified a strong theme of public health officials feeling that their expertise was overshadowed by political priorities. They reported feeling undervalued despite sustained, high-intensity workloads and described a pre-COVID, system-wide public health restructuring which they believed weakened institutional capacity to respond to the emergent pandemic. Some also highlighted perceived inequities in compensation and recognition relative to other clinical sectors, as described by the following participant,

> “*There was a lot of inequity in pay and respect. I felt that the provincial government really disrespected public health, the role of Public Health…. We were extremely disrespected*” (Decision-maker, Provincial, DM01).

### COVID-19 Vaccine allocation and implementation

The second case study explored the decision-making process around COVID-19 vaccine prioritization policies and their implementation. The federal government was the primary actor responsible for procuring vaccines and developing national recommendations (through NACI, the National Advisory Committee on Immunization), which guided COVID-19 vaccine allocation prioritization. Initial vaccine distribution to provinces was per-capita, however this changed once local realities and equity-data, largely driven by municipalities and with significant input from the province of Ontario, allowed for prioritized vaccine access based on disease burden and structural inequities. Ontario decision-makers and advisors described ongoing but inconsistent engagement with their federal counterparts, noting both alignment around scientific objectives and points of tension when political or logistical realities influenced decisions. Ultimately, the Ontario government held decision-making authority on how vaccines were allocated and delivered in the province, yet participants described a lack of clarity regarding how policy decisions were being made. Participants attributed vaccine prioritization and distribution decisions to various actors including the Ontario Ministry of Health, Chief Medical Officer of Health Ontario, and the Ontario Science Table (a group of scientific experts and health system leaders who evaluated and reported on emerging evidence relevant to the COVID-19 pandemic to inform Ontario’s response; Institute for Health Emergencies and Pandemics, n.d.).

Participants described the early vaccine rollout in the province as highly centralized, hierarchical, and top-down, with one participant describing it as,

> “*very top-down. It was very dictated. It was a military operation*” (Advisor, Municipal A17).

Ontario public health professionals described that their expertise was not sufficiently considered in the early vaccine policies, as seen in the following quote,

> *“it felt very, I would, say top heavy in this response.…The initial vaccine rollout was being organized, it seemed, without a lot of professional public health opinion.…There wasn’t a single public health physician until we really, like, pushed for it” (Advisor, Municipal DM4)*.

Participants said that the initial priority in the first several weeks of vaccine availability was to administer as many vaccines as possible, as quickly as possible, and participants perceived a lack of health equity consideration in decision-making for this early period. As the disproportionate impact of COVID-19 on sub-populations became more apparent, the government revised its approach, as seen in the following quote by a community representative,

> *“I think health equity was considered as the government was made to consider it. So, as they were faced with different trends of how the pandemic was impacting different communities, they, I think, were forced to respond to that.”* (Community Representative, Federal, CR19)

This decision to shift from a per-capita allocation model to one based on neighbourhood-level risk was perceived to be largely driven by accumulating epidemiological and socio-demographic data identifying COVID-19 disparities, modelling outputs (in particular from the Ontario Science Table), and increasing pressure from public health actors and community advocates to ensure the prioritization reflected local realities. As one participant noted,

> “[it was] *really the data that the Ontario Science Table put together… where you basically had the deciles, you know, of COVID and the deciles of vaccine, and it showed the mismatch…that was an immediate like, ‘we got to recalibrate this’”* (Provincial, Decision-maker, DM5).

Collectively, the lack of health equity considerations and community engagement, limited input from public health experts, and data from the Ontario Science Table showing disparities drove the provincial government to change its course. One municipal advisor noted,

> *“had health equity been the consideration upfront and first, I think maybe the provincial direction may have been different”* (Advisor, Municipal, A23)

This shift informed Ontario’s ‘hotspot’ policy, which prioritized COVID-vaccines for geographic regions with rapidly increasing COVID-19 cases. These hotspots often represented regions with socioeconomic and material deprivation and an over-representation of racialized, newcomer and marginalized communities. Participants, including both federal and provincial decision-makers, described strong support towards this response and its effectiveness. For instance, one participant said,

> “*the premier was able to say, ‘take the fire hose where the fire is*,’” (Advisor, Provincial, A6).

Thus, in the second round of vaccine roll-out, decision-making in the province was perceived to be more adaptive, collaborative, and responsive to community-leadership and tailored strategies. Ongoing feedback loops across government levels and among decision-makers, advisors and community representatives guided allocation and implementation decisions. Public health units worked closely with hospitals, primary care teams, pharmacies, community health centers, schools, long-term care homes, businesses, faith-based organizations, and community-based organizations. As noted by one participant, “to their credit”, public health units provided communities with the resources and flexibility (for instance, through unrestricted funding) to tailor their strategies to support vaccine uptake. This funding covered costs such as space rental, translation, coordination support, personal protective equipment, and outreach staffing. Public health units also established governance structures such as vaccine readiness networks, joint operations tables, and population-specific planning tables, which allowed the decentralized public health units to engage with communities, coordinate regional operations and liaise with the provincial government. One participant described,

> “*we had what we called Population Planning Tables. We had an Indigenous planning table, we had a health care worker planning table, we had an older adults planning table, we had our Black, African, and Caribbean community planning table… These were places and spaces where we could then gather insights from partners to inform our decision-making*” (Advisor, Municipal, A26).

Municipal advisors also commended the willingness of the provincial and federal government to work alongside community, with one participant saying,

> *“at the regional command tables that we were supporting, they heard us and they [federal government] made decisions quickly. So again, that was refreshing and needed” (Advisor, Municipal, A7)*.

Data, coupled with community engagement, played a critical role in identifying gaps and supporting vaccine uptake. For example, communities challenged the dominant narratives of ‘vaccine hesitancy’ to reveal structural access challenges to access. One participant described,

> “*we knew from the data where transmission was highest, but we brought community leaders together to explain why… and then worked together to decide what was actually needed— smaller local clinics, ambassadors at the door, no ID, different hours*” (Advisor, Municipal, A26).

The resulting vaccine delivery models were diverse and prioritized engagement with faith leaders, presence in community gathering spaces, and tailored supports to high-risk populations and settings including congregate living environments, essential and frontline workers, shelters, encampments, and neighborhoods experiencing disproportionate transmission. In turn, these findings were fed back to the public health units, who used the implementation data to advocate for upstream policies pertaining to regional vaccine allocation, paid sick leave, and supports for businesses. Public health officials also credited the NACI guidelines, which included prioritizations for racialized, marginalized and Indigenous populations, and supported locally-tailored implementation in Ontario. One federal advisor stated that NACI’s decision to include these populations was due to data generated at the municipal level, and reflects the inter-governmental coordination that shaped vaccine policies over the course of the response,

> *“In the second stage…NACI put in racialized groups because we had started to see some data out of Toronto, and then I think out of Halifax as well, that people from Black communities were being affected by COVID more frequently. And so, we had never done this for a recommendation before, but we did put in racialized groups as being prioritized” (Advisor, Federal, A03)*.

Despite the positive reception of the revised vaccine prioritization policies, some community representatives felt that their specific needs were not considered (e.g., immunocompromised patients, caregivers). Community representatives also highlighted the importance of considering implementation when shaping policy. Some expressed dissatisfaction with the prioritization of certain populations for vaccination in the absence of adequate resources and supports to facilitate respectful and culturally appropriate vaccine delivery. For example, one participant described an effort to vaccinate migrant workers upon arrival to the Toronto airport, yet noted a lack of explanation to the workers (who often spoke English as a second language) about the vaccine and potential adverse effects, a lack of disclosure that the vaccine was not mandatory, and limited supports for someone experiencing an adverse effect.

## Discussion

We conducted a large, systematic assessment of how COVID-19 policy decisions were made to identify important elements to inform future pandemic preparedness. The evaluated case studies suggest that future responses must incorporate a clear, implementable pandemic preparedness response plan that includes: guidance on jurisdictional decision-making including considerations for centralized or decentralized policy based on context and need; mechanisms to rapidly and meaningfully engage partners and communities in decision making; meaningful integration of public health expertise as core to decision making; and clarity on roles and coordination processes across government, researchers, communities, and other sectors.

The case studies demonstrated that public health measures were initially determined in a decentralized, bottom-up manner but then reverted to a stringent top-down structure, led by provincial actors, including cabinet and elected officials. As a result, adherence to and effectiveness of, these public health measures, such as masking or lockdowns, varied tremendously, as previously described in the literature.^5, 6^ In contrast, vaccine prioritization policies were initially top-down yet quickly moved to a collaborative model that relied heavily on local and community input to shape and implement vaccine prioritization and administration. Across both cases, the importance of tailored implementation considerations in decision-making emerged as a central theme, as did the lack of guidance on when decisions should be applied centrally versus allow for local flexibility. Given the emergence of implementation science, a robust pandemic preparedness plan should consider implementation determinants impacting policy, as well as the strategies to maximize policy effectiveness. A pandemic plan should also consider the mechanisms of policy uptake and impact, including the actors required to rapidly inform decision making and implementation. Thus, preparedness plans should not be treated as static documents, and should be regularly updated to reflect key actors, population needs, and processes for decision making and implementation, so they can be meaningfully and rapidly operationalized in an emergent infectious disease outbreak.

Canada implemented several recommendations from previous pandemic reviews to the COVID-19 response, including strengthening federal-provincial coordination, and expanding infectious disease surveillance capacity. However, notable gaps persisted. A 2021 Auditor General of Canada report identified multiple gaps, including in governance.^28^ Our study confirms this, with participants describing governance tensions when centralized coordination conflicted with local flexibility and ability to provide a tailored response. The Federal *Time to Act* report, which reviewed lessons learned from Canada’s COVID-19 response, similarly notes that while expert advisory structures were robust, their influence was often diluted by political decision-making processes and inconsistent pathways for integrating community and frontline insights into formal policy channels.^7^ This finding was confirmed in our study and participants described ambiguity regarding the authority by which decisions were made in the province. Public health officials expressed deep frustrations in not being adequately consulted, or having their expertise respected, particularly as pertaining to top-down, provincial public health measures and their rollbacks, which they believed impacted policy effectiveness.

The vaccine case study demonstrated the value of intergovernmental coordination and the necessity to have mechanisms in place for collaborative governance. The federal NACI created important national consistency by identifying high-risk populations including long-term care, older adults, Indigenous, racialized and marginalized communities. By recognizing disproportionate risks and inequities, this framework provided provinces and municipalities with the legitimacy to prioritize these populations and offer tailored supports, based on population needs. The case also revealed the need for detailed, pre-established mechanisms for intergovernmental decision-making that are regularly tested via response preparedness plans, given that most of these coordination mechanisms were developed reactively in response to the emergency.^28^

We also identified two key facilitators to pandemic policy decision-making. The first is the need for rapidly available, granular, and equity-rooted data. Participants noted the absence of such data at the provincial level; the province’s shift to utilizing postal-code data to determine vaccine allocation (which later became the hotspot strategy) was developed in lieu of access to complete, equity-based data as part of routine emergency preparedness infrastructure. Similar challenges were observed across Canada, and data show that jurisdictions with strong local data and analytic capacity were better positioned to respond.^7, 17^ Participants also noted the historic under-investments into public health data platforms; these systemic gaps were perceived to weaken institutional response capacity. Second, participants described a lack of pre-existing structures to bring together governments, public health units and community organizations. Although these relationships and coordination tables were rapidly developed and were critical to implementation success, it reflects a gap in preparedness, and left some communities feeling excluded or unsupported. Further, participants described the difficulty of building trust-based relationships, especially with marginalized communities, in the midst of a health emergency.^17, 29–31^ These findings reflect a longstanding, structural governance gap in pandemic preparedness and reaffirm the need to establish relationships and test coordination mechanisms prior to the next health emergency.^7, 17, 31, 32^

This study has limitations. While we aimed to use purposeful and maximum variation sampling to identify and include representatives of diverse community groups, we were challenged to ensure saturation across our community participants, who shared unique experiences shaped by intersecting lived experiences. We did not include Indigenous communities and organizations, which omits important perspectives on equity and culturally responsive policies and their implementation.^22, 30, 32^ Included federal actors were limited to those involved in public health (e.g., PHAC) and did not include federally-elected politicians. Despite extensive recruitment efforts, the small sample size of decision-makers, particularly at the federal level, relative to advisors and community representatives may have constrained the depth of insights into federal policy decision processes. Additionally, the reliance on interviews introduces potential recall bias, particularly for events that occurred over a year prior to data collection. Finally, we examined decision-making in a single Canadian province and recommendations may not be directly transferrable to all settings; however, the broad themes and patterns are reflective of other jurisdictions and have implications for global pandemic preparedness.^33, 34^

In conclusion, our study highlights the tensions between centralized coordination and local flexibility, demonstrating the critical role of public health units and community organizations in supporting the shaping of policies that were feasible and responsive to local realities. It also highlights the continued need to establish clear governance structures, defined decision-making processes, and effective coordination mechanisms that are operationalized and tested before a health emergency. The effectiveness of these processes depend on the availability of granular, rapidly-accessible data and pre-existing, trusted community relationships. Finally, our findings highlight the need to consider implementation at the onset of policy design, rather than as a downstream process.

## Data Availability

Due to the sensitive and potentially identifying nature of the qualitative interviews, raw transcripts cannot be made publicly available. Anonymized data subsets can be made available by the corresponding author upon reasonable request.

## Acknowledgements

The authors would like to thank Dr. Stephen Lucas for supporting results interpretation and manuscript development and Christina Chiu for supporting manuscript preparation.

## Supporting information

**S1 File. COREQ Checklist.**

**S2 File. Interview Guide | Public Health Decision makers and Community Representatives.**

**S3 File. Reflexivity Statement (continued).**

**S4 File. NFRF Protocol.**

